# Evaluation of the Ayora Score against all-cause and cardiovascular mortality in US adults: a pre-registered cohort study in NHANES 2005–2010

**DOI:** 10.64898/2026.12.21.26371171

**Authors:** Anusha Thondepu, Rajeev Khanna

## Abstract

**Background:** The Ayora Score, a physician-authored, rules-based health index, had not been evaluated against health outcomes.

**Objective:** To evaluate whether the score’s laboratory core is associated with all-cause and cardiovascular mortality and adds discrimination beyond age and sex.

**Methods:** Pre-registered evaluation of adults aged ≥20 years in the fasting subsample of the National Health and Nutrition Examination Survey (NHANES) 2005–2010, linked to the National Death Index through 2019. Scores from 10 blood markers, produced by a frozen engine, were locked before outcome data were read. We fitted survey-weighted Cox models adjusted for age and sex and assessed Harrell’s C and observed 10-year mortality by decile.

**Results:** Among 6,721 participants, 1,114 died (355 cardiovascular; median follow-up 133 months). Each 10-point lower score was associated with higher all-cause mortality (hazard ratio [HR] 1.21, 95% CI 1.17–1.26). The lowest quartile had 1.89 times the hazard of the highest (1.55–2.29), but the two highest quartiles did not differ (0.95, 0.75–1.21), and proportional hazards did not hold. The score added little discrimination to age and sex (ΔC 0.009, 0.007– 0.012; phenotypic age, 0.025). For cardiovascular mortality the HR was 1.24 (1.16–1.32); the gain over PREVENT was imprecise (ΔC 0.005, <0.001–0.017). HRs exceeded 1 in every pre-specified subgroup (95% CI including 1 at ages 20–39 years and in Other Hispanic participants) and varied by sex and age. A post hoc crossover adjustment gave HR 1.22 (1.17–1.26).

**Conclusions:** In a US national cohort, a lower laboratory-core Ayora Score was associated with higher all-cause mortality independent of age and sex, mainly in the lower half of scores, with little added discrimination. The registered “Strong” classification relied on a post hoc reading of the gradient criterion. The study cannot show that changing a score changes risk.

**Registration:** OSF Preregistration https://osf.io/ukj7p.

**Funding:** Rajeev Khanna, MD, and Sarasa LLC; no external funding.

## Introduction

Composite health indices, offered by some preventive and longevity clinics, summarize routine laboratory results into a single number. Some are derived statistically, such as phenotypic age, which combines nine blood markers and chronological age into a mortality-weighted measure. [1,2] Others are authored by clinicians from expert rules, without fitting to outcome data; whether they predict health outcomes has to be tested.

NHANES, linked to the National Death Index,[3] provides laboratory data on a national sample with more than a decade of mortality follow-up and is widely used to evaluate risk scores and aging measures.[2] Because the score’s owner paid for this evaluation, we registered the study in advance, locked the scores before any outcome data were read and followed the TRIPOD+AI reporting guideline.[4]

The Ayora Score is a physician-authored, rules-based index intended as decision support in preventive and primary care: it helps a clinician decide which profiles warrant closer review and does not diagnose disease or direct treatment. It had not been evaluated against any health outcome.

We therefore evaluated the laboratory core of the Ayora Score in NHANES 2005–2010. The registered hypotheses were that a lower score at baseline is associated with higher all-cause mortality independent of age and sex, with a graded (monotonic) relationship across score bands, analyzed as quartiles (H1, primary); that the score adds discrimination for all-cause mortality beyond age and sex (H2); that it is associated with cardiovascular mortality and adds to the American Heart Association PREVENT equations in adults aged 30–79 years without cardiovascular disease (H3); and that the association holds across sex, age, race and ethnicity, and income subgroups (H4).

## Methods

### Study design and registration

This is an external evaluation of an existing index in a national cohort, reported according to TRIPOD+AI for evaluation studies[4] (Supplementary Table S5) and STROBE,[5] as registered. The protocol (15 November 2026) was registered on the Open Science Framework on 21 November 2026 (https://osf.io/ukj7p), before outcome data were linked; the registration was made public on 20 December 2026. Four dated updates (25 and 29 November, 13 and 16 December 2026) recorded the score lock and file hashes, the completed primary analysis and classification decision, and the post hoc crossover files and their result.

### Data source and participants

NHANES is a continuous, multistage probability survey of the civilian, non-institutionalized US population conducted by the National Center for Health Statistics (NCHS).[6] We used the 2005–2006, 2007–2008 and 2009–2010 cycles, which measured all 10 score markers with the same standard CRP assay and allow at least nine years of follow-up. Mortality was ascertained from the NCHS 2019 public-use Linked Mortality Files.[3]

Participants were eligible if aged 20 years or older, examined at the mobile examination center, in the morning fasting subsample (fasting weight above zero) and eligible for mortality linkage. Pregnant participants, those without follow-up time and those whose score the engine suppressed as insufficient were excluded (Figure 1, Supplementary Table S1).

**Figure 1.**
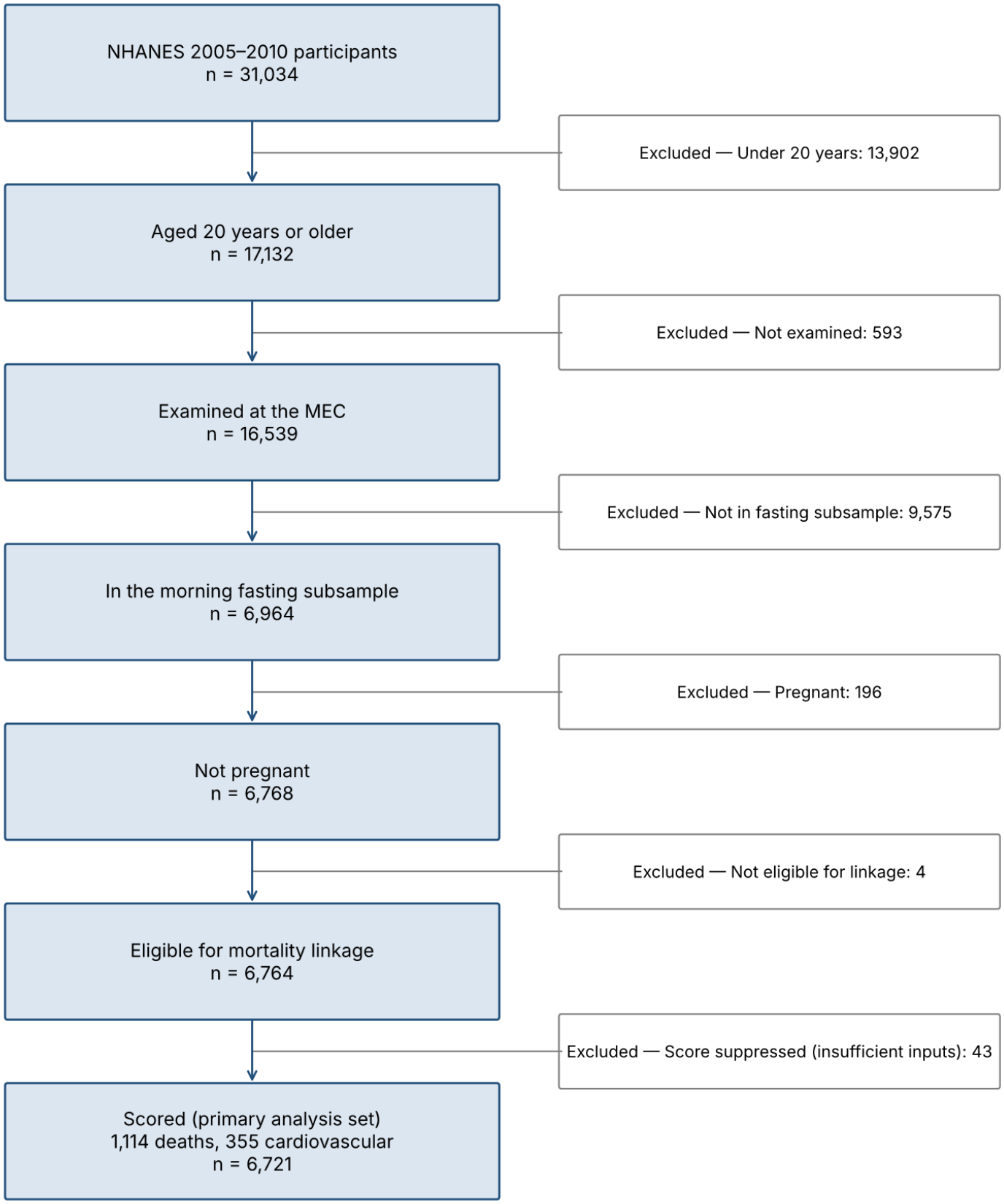
Participant flow. Numbers excluded at each step are shown; no participant lacked follow-up time. The 43 participants whose scores were suppressed are described in the Results.

### Index: the Ayora Score (laboratory core)

The primary score was computed from 10 markers: apolipoprotein B (ApoB), HDL cholesterol, LDL cholesterol, triglycerides, C-reactive protein (CRP), fasting insulin, glycated hemoglobin (HbA1c), fasting plasma glucose, uric acid and gamma-glutamyl transferase (GGT). Non-HDL cholesterol was supplied to the engine as a derived input. Markers were measured once, at baseline; assay methods by cycle are given in Supplementary Table S2.

Data-handling decisions were fixed in the registration before the lock. Triglycerides, LDL cholesterol, fasting glucose and fasting insulin were set to missing outside a fasting window of 8.5 to under 24 hours. CRP at or below the detection limit was entered as a bound (<0.2 mg/L). LDL cholesterol (Friedewald) was left missing, as released, when triglycerides exceeded 400 mg/dL.[7] Serum creatinine for 2005–2006 (used for phenotypic age and for estimated glomerular filtration rate by the CKD-EPI 2021 equation[8] in PREVENT; not a score input) was calibrated with the NCHS equation, age was top-coded at 80 years, “refused” and “don’t know” codes were set to missing, and no input was imputed.

Scores were produced by a single frozen build of the scoring engine (AyoraHealth-USER v4.2 Clinical, identified by its SHA-256 hash in the registration) through a runner that accepts no other build, checks five reference patients and scores the cohort twice, keeping output only if both passes agree. Higher scores indicate a more favorable profile (observed range 9–99). With the laboratory core alone, the score covers at most four of the index’s nine domains, so every score is labeled provisional; the engine withholds a score when too few inputs are present. The scoring rules, weights and cut-points are proprietary and are not disclosed.

### Outcomes

The primary outcome was all-cause mortality. The secondary outcome was cardiovascular mortality (underlying cause coded as diseases of the heart or cerebrovascular disease, UCOD_LEADING 001 or 005). Cancer mortality (UCOD_LEADING 002) was exploratory. Follow-up ran from the examination to death or 31 December 2019. Deaths were ascertained by probabilistic linkage, without involvement of the study team.

### Other variables

Age, sex, race and ethnicity, income-to-poverty ratio and diabetes (self-report or HbA1c ≥6.5%) were taken from NHANES. Smoking status, body mass index and systolic blood pressure were used to describe participants and in a sensitivity analysis. Ten-year cardiovascular risk was computed with the AHA PREVENT base equations[9] using the preventr package (version 0.11.0),[10] supplemented by our implementation of the published equations for 31 participants outside the package’s limits but within the published range.

### Sample size

No sample-size target was set because the data already existed; all eligible participants were analyzed.

### Statistical analysis

All analyses accounted for the NHANES design, with strata, primary sampling units and fasting-subsample weights (the two-year fasting weight divided by three for the three pooled cycles). [6,11] The design was specified on the full NHANES file and the analysis set analyzed as a subpopulation. Estimates are survey-weighted unless stated otherwise; counts are unweighted.

#### Association (H1)

Survey-weighted Cox proportional hazards models, adjusted for age and sex, estimated the hazard ratio per 10-point lower score and by survey-weighted score quartile (cut-points 62, 77 and 90), with the highest quartile as reference. A trend test entered the quartile number as a continuous term. Age-standardized mortality (deaths per 1,000 person-years) by quartile used direct standardization to the survey-weighted age distribution of the analysis set in four groups (20–39, 40–59, 60–79 and ≥80 years), with 95% intervals from the bootstrap replicate weights. Proportional hazards were assessed with scaled Schoenfeld residuals.[12]

#### Discrimination (H2)

Harrell’s C,[13] weighted by the survey weights, was compared between Cox models fitted with survey weights, with age and sex and with age, sex and the score; the 10-year cumulative/dynamic area under the curve (marker, the Cox linear predictor; cases, deaths within 10 years; controls, participants alive and under follow-up beyond 10 years), with survey weights multiplied by inverse-probability-of-censoring weights from a weighted Kaplan–Meier estimate of censoring, was also reported, without a confidence interval.[14] Confidence intervals for C and ΔC came from 500 survey-bootstrap replicates (Canty–Davison bootstrap of primary sampling units).[15] Phenotypic age, derived in NHANES, was added to age and sex as a reference benchmark.

#### Cardiovascular mortality (H3)

Cause-specific Cox models (other deaths censored) and Fine–Gray subdistribution models (other deaths as competing risks; robust variance clustered on primary sampling unit) estimated the hazard ratio per 10-point lower score.[16] Cumulative incidence of cardiovascular death at 10 years by quartile used the weighted Aalen–Johansen estimator. In adults aged 30–79 years without self-reported cardiovascular disease and with a valid PREVENT estimate, C was compared between PREVENT alone (logit of predicted risk) and PREVENT plus the score.

#### Calibration

Because the score is an index rather than a probability, no score-to-risk mapping was fitted. Calibration was assessed as observed 10-year all-cause mortality (weighted Kaplan–Meier) by score decile.

#### Subgroups (H4)

Hazard ratios, C and observed 10-year mortality by quartile were estimated by sex, age group (20–39, 40–59, 60–79 and 80+ years), race and ethnicity, income-to-poverty ratio (<1.3, 1.3–3.5, ≥3.5) and diabetes, with interaction tested by a design-based Wald test (regTermTest in the survey package) of the score-by-subgroup product terms in a survey-weighted Cox model adjusted for age and sex (age only for the sex interaction).

#### Sensitivity analyses

Registered sensitivity analyses excluded deaths in the first two years (S1); excluded participants with self-reported cardiovascular disease or cancer at baseline (S2); added smoking, body mass index and systolic blood pressure (S3, complete cases); and used a score computed from every marker available in each cycle (S7). Sensitivity analyses S4–S6 were registered for a second phase.

#### Post hoc sensitivity analysis

After the primary results were known, NCHS documentation showed that ApoB and fasting glucose were measured on different instruments in 2005–2006 and that NCHS recommends crossover equations (2007–2008 scale: ApoB = 0.923 × 2005–2006 value; glucose = 2005–2006 value + 1.148 mg/dL).[17] In one exploratory analysis, both were applied to the 1,824 participants from 2005–2006 (27.1%), the scores were recomputed by the frozen engine and the primary model was repeated. The adjusted files were hashed and recorded in the 13 December 2026 registration update before any model was fitted, and the result was recorded in the update of 16 December 2026 (Supplementary Table S4).

#### Missing data

No input was imputed. Suppressed participants were compared with scored participants, and covariates were handled by complete-case analysis in S3.

#### Locking and software

The analysis script was frozen, and its SHA-256 hash posted to the registration, before outcome data were linked; it was run once in full, unchanged; the death count was obtained beforehand from the same code. Analyses used R 4.4.2 with the survey (4.4-8) and survival (3.7-0) packages; seed 20261124.

### Ethics

The study used only public, de-identified NCHS data; NHANES participants gave informed consent, and protocols were approved by the NCHS Research Ethics Review Board. No institutional review board reviewed this analysis (see Declarations).

### Patient and public involvement

Patients and the public were not involved in the design, conduct or reporting of this study.

## Results

### Participants

Of 31,034 NHANES participants in 2005–2010, 6,764 met the eligibility criteria; the engine suppressed 43 scores as insufficient, leaving 6,721 participants in the primary analysis set (Figure 1). Over a median follow-up of 133 months (72,528 person-years) there were 1,114 deaths, of which 355 were cardiovascular and 252 from cancer. In survey-weighted terms (Table 1), mean age was 47.0 years (SD 16.7), 51.0% were women and the mean score was 74.5 (SD 17.3; median 77, interquartile range 62–90).

**Table 1.** Characteristics of the 6,721 participants (survey-weighted)

| **Characteristic** | **Unit** | **Summary** | **Value** | **% missing** |
|---|---|---|---|---|
| Participants |  | n | 6,721 |  |
| Age (top-coded at 80) | years | mean (SD) | 47.0 (16.7) | 0.0 |
| Age group |  | n (weighted %) |  | 0.0 |
| 20–39 |  |  | 2,143 (36.7) |  |
| 40–59 |  |  | 2,256 (39.3) |  |
| 60–79 |  |  | 1,868 (19.8) |  |
| 80+ |  |  | 454 (4.3) |  |
| Sex |  | n (weighted %) |  | 0.0 |
| Female |  |  | 3,404 (51.0) |  |
| Male |  |  | 3,317 (49.0) |  |
| Race and ethnicity |  | n (weighted %) |  | 0.0 |
| Mexican American |  |  | 1,250 (8.2) |  |
| Other Hispanic |  |  | 624 (4.6) |  |
| Non-Hispanic White |  |  | 3,270 (70.2) |  |
| Non-Hispanic Black |  |  | 1,275 (11.0) |  |
| Other/multiracial |  |  | 302 (6.0) |  |
| Income-to-poverty ratio |  | n (weighted %) |  | 7.7 |
| <1.3 |  |  | 1,851 (19.3) |  |
| 1.3–3.5 |  |  | 2,426 (37.3) |  |
| ≥3.5 |  |  | 1,928 (43.4) |  |
| Diabetes (self-report or HbA1c ≥6.5%) |  | n (weighted %) |  | 0.0 |
| Yes |  |  | 999 (10.3) |  |
| No |  |  | 5,722 (89.7) |  |
| Smoking status |  | n (weighted %) |  | 0.1 |
| Never |  |  | 3,596 (53.1) |  |
| Former |  |  | 1,705 (24.9) |  |
| Current |  |  | 1,413 (22.0) |  |
| Body mass index | kg/m<sup>2</sup> | mean (SD) | 28.7 (6.7) | 1.4 |
| Systolic blood pressure (mean of readings) | mmHg | mean (SD) | 120.8 (17.0) | 3.7 |
| Ayora Score, primary (10 markers) | points 0–100 | mean (SD) | 74.5 (17.3) | 0.0 |
| Ayora Score, primary (10 markers) | points 0–100 | median (IQR) | 77 (62–90) | 0.0 |
| Apolipoprotein B | mg/dL | mean (SD) | 95 (25) | 0.2 |
| HDL cholesterol | mg/dL | mean (SD) | 54 (16) | 0.1 |
| LDL cholesterol (Friedewald, fasting) | mg/dL | mean (SD) | 116 (35) | 2.9 |
| Triglycerides (fasting) | mg/dL | median (IQR) | 109 (76–158) | 0.8 |
| C-reactive protein (standard assay) | mg/L | median (IQR) | 1.8 (0.7–4.3) | 0.0 |
| CRP below detection limit (<0.2 mg/L) |  | n (weighted %) | 177 (3.4) |  |
| Insulin (fasting) | µU/mL | median (IQR) | 9.2 (5.8–15.2) | 1.6 |
| HbA1c | % | mean (SD) | 5.6 (0.9) | 0.3 |
| Glucose (fasting plasma) | mg/dL | mean (SD) | 105 (29) | 0.7 |
| Uric acid | mg/dL | mean (SD) | 5.5 (1.4) | 0.5 |
| Gamma-glutamyl transferase | U/L | median (IQR) | 20 (14–30) | 0.5 |

Survey-weighted with fasting-subsample weights, strata and primary sampling units. Percentages are weighted; counts and the share missing are unweighted. Markers are the values entered into the score (fasting window applied to triglycerides, LDL cholesterol, glucose and insulin). Race and ethnicity categories as defined by NHANES. IQR, interquartile range; SD, standard deviation.

### Association with all-cause mortality (H1)

Each 10-point lower score was associated with higher all-cause mortality (HR 1.21, 95% CI 1.17–1.26; Table 2). Compared with the highest quartile, the hazard ratio was 1.89 (1.55–2.29) in the lowest quartile and 1.35 (1.09–1.69) in the second; the third quartile did not differ from the highest (0.95, 0.75–1.21). The trend across quartiles was significant (HR per quartile 0.77, 0.72– 0.82, from lowest to highest), but the quartile estimates were not strictly ordered; the gradient lay below a score of 78. Age-standardized mortality was 17.9, 13.9, 10.0 and 9.8 deaths per 1,000 person-years from the lowest to the highest quartile (Figure 2). The proportional hazards test flagged the score (p = 0.01), so the hazard ratio is an average over follow-up.

**Figure 2.**
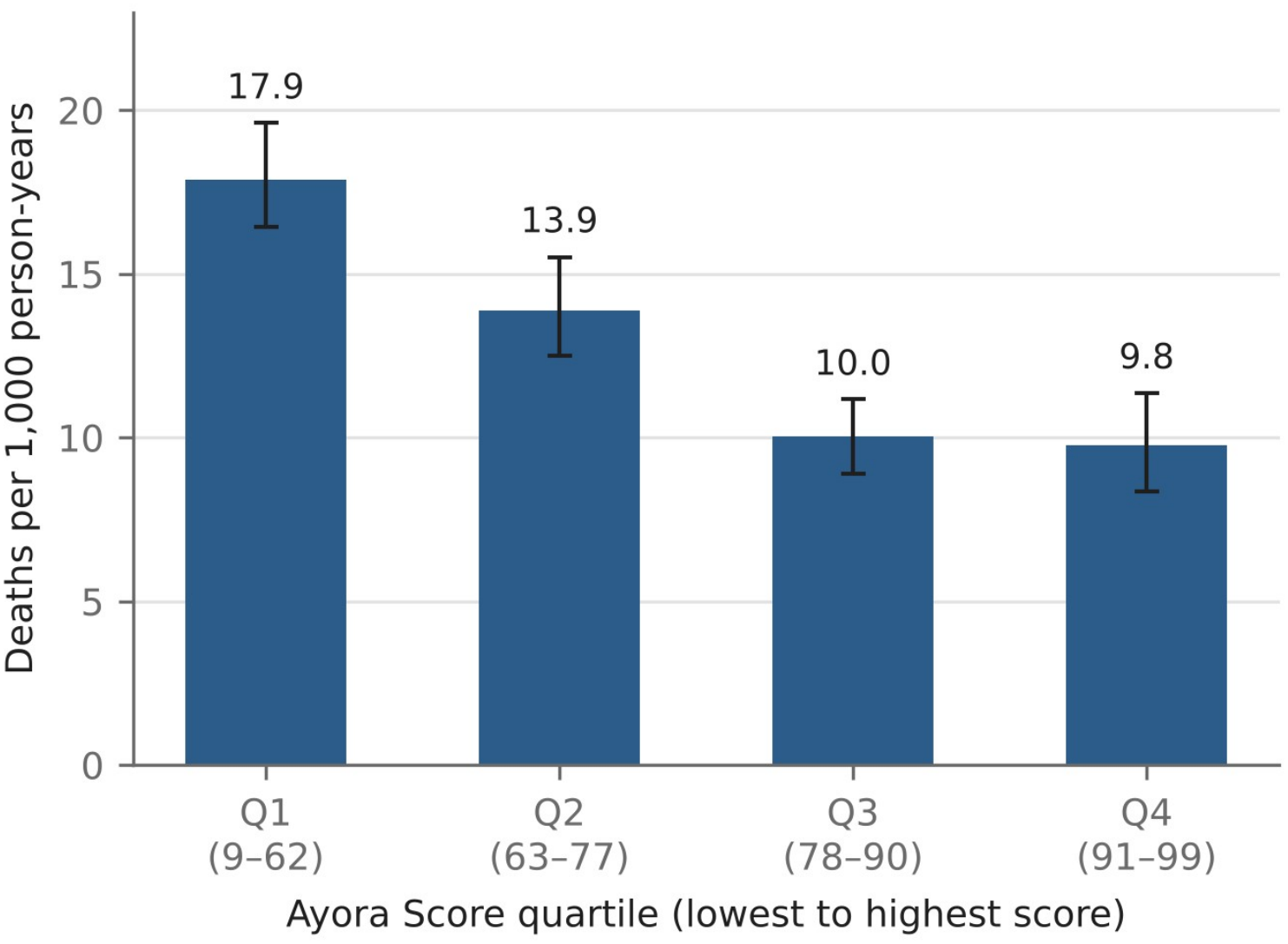
Age-standardized all-cause mortality by Ayora Score quartile, deaths per 1,000 person-years, with bootstrap 95% confidence intervals.

**Table 2.** Association of the Ayora Score with mortality and added discrimination.

| **Analysis** | **n / deaths** | **Estimate (95% CI)** |
|---|---|---|
| **All-cause mortality, HR (age- and sex-adjusted)** |  |  |
| Per 10-point lower score | 6,721 / 1,114 | 1.21 (1.17–1.26) |
| Quartile 1 (score 9–62) vs quartile 4 | 1,912 / 400 | 1.89 (1.55–2.29) |
| Quartile 2 (63–77) vs quartile 4 | 1,767 / 344 | 1.35 (1.09–1.69) |
| Quartile 3 (78–90) vs quartile 4 | 1,719 / 253 | 0.95 (0.75–1.21) |
| Quartile 4 (91–99), reference | 1,323 / 117 | 1.00 |
| Trend, per quartile (lowest to highest) | 6,721 / 1,114 | 0.77 (0.72–0.82) |
| **Discrimination, all-cause mortality** |  |  |
| C: age + sex → + Ayora Score | 6,721 / 1,114 | 0.853 → 0.862; ΔC 0.009 (0.007–0.012) |
| 10-year AUC: age + sex → + Ayora Score | 6,721 / 1,114 | 0.872 → 0.881 |
| C, both-score participants: + Ayora Score | 6,595 / 1,091 | ΔC 0.009 (0.007–0.011) |
| C, both-score participants: + phenotypic age (benchmark) | 6,595 / 1,091 | 0.853 → 0.877; ΔC 0.025 (0.021–0.029) |
| **Cardiovascular mortality** |  |  |
| Cause-specific HR per 10-point lower score | 6,721 / 355 | 1.24 (1.16–1.32) |
| Fine–Gray subdistribution HR per 10-point lower score | 6,721 / 355 | 1.20 (1.11–1.29) |
| C: PREVENT → PREVENT + Ayora Score (30–79 y, no CVD) | 3,849 / 99 | 0.850 → 0.856; ΔC 0.005 (<0.001–0.017) |
| **Exploratory: cancer mortality** |  |  |
| Cause-specific HR per 10-point lower score | 6,721 / 252 | 1.14 (1.05–1.24) |

HR, hazard ratio; C, Harrell’s C; AUC, cumulative/dynamic area under the curve with inverse-probability-of-censoring weights. Quartile cut-points (survey-weighted): 62, 77 and 90. Counts are unweighted. Confidence intervals for C and ΔC from 500 survey-bootstrap replicates. ΔC was computed from unrounded C statistics, so it can differ by 0.001 from the difference of the rounded values.

Against the registered criteria, the principal investigator classified the result as Strong on 27 November 2026, after seeing the results, by reading the gradient criterion as the trend test. Under the stricter reading that also requires ordered quartile estimates, this element would not be met; both readings are recorded in the registration update.

### Discrimination (H2)

Adding the score to age and sex increased Harrell’s C from 0.853 to 0.862 (ΔC 0.009, 95% CI 0.007–0.012) and the 10-year AUC from 0.872 to 0.881 (Table 2). In the 6,595 participants with both measures, phenotypic age increased C by 0.025 (0.021–0.029), compared with 0.009 (0.007–0.011) for the score.

### Cardiovascular mortality (H3)

Each 10-point lower score was associated with higher cardiovascular mortality (cause-specific HR 1.24, 1.16–1.32; Fine–Gray subdistribution HR 1.20, 1.11–1.29). Ten-year cumulative incidence of cardiovascular death was 4.7%, 3.3%, 2.8% and 1.2% from the lowest to the highest quartile. The PREVENT comparison included 3,849 participants aged 30–79 years with a valid PREVENT estimate (99 cardiovascular deaths; exclusions in Supplementary Table S1). Adding the score to PREVENT changed C from 0.850 to 0.856 (ΔC 0.005, 95% CI <0.001–0.017), an imprecise estimate. As anticipated in the registration, this set under-represents people with severe obesity.

### Calibration

Observed 10-year mortality fell from 16.6% in the lowest score decile to 3.4% in the highest, with no reversal between adjacent deciles (Figure 3). These are crude observed risks, not adjusted for age.

**Figure 3.**
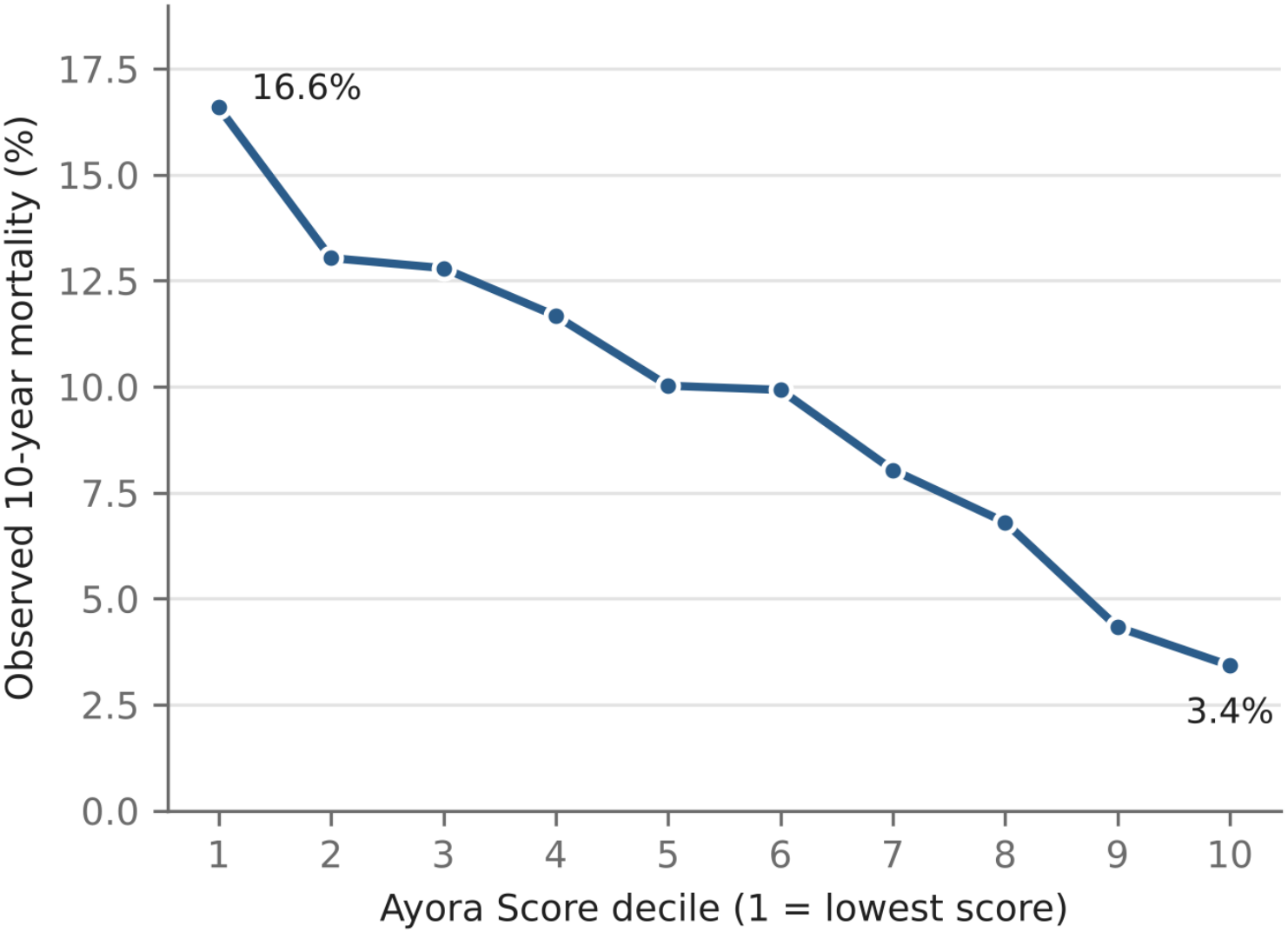
Observed 10-year all-cause mortality by Ayora Score decile (weighted Kaplan–Meier; crude, not adjusted for age); decile 1 = lowest score.

### Subgroups (H4)

The hazard ratio per 10-point lower score was above 1 in every subgroup (Table 3, Figure 4). It was higher in men (1.30, 1.23–1.38) than in women (1.14, 1.08–1.19; interaction p = 0.0004) and differed by age (p = 0.0001): it was highest at 40–59 years (1.42, 1.32–1.54), lowest at 20–39 years (1.05, 0.83–1.33; 29 deaths) and, among older participants, lower at 80 years and older (1.11, 1.04–1.18) than at 60–79 years (1.23, 1.18–1.28). The confidence interval also included 1 in Other Hispanic participants (1.11, 0.95–1.30). Interactions with race and ethnicity (p = 0.079), income (p = 0.45) and diabetes (p = 0.70) were not significant. Observed 10-year mortality was not ordered across quartiles at ages 60 years and older, in participants with diabetes (second quartile 28.8% vs 25.6% in the lowest) and in the smaller race and ethnicity groups (Table 3).

**Figure 4.**
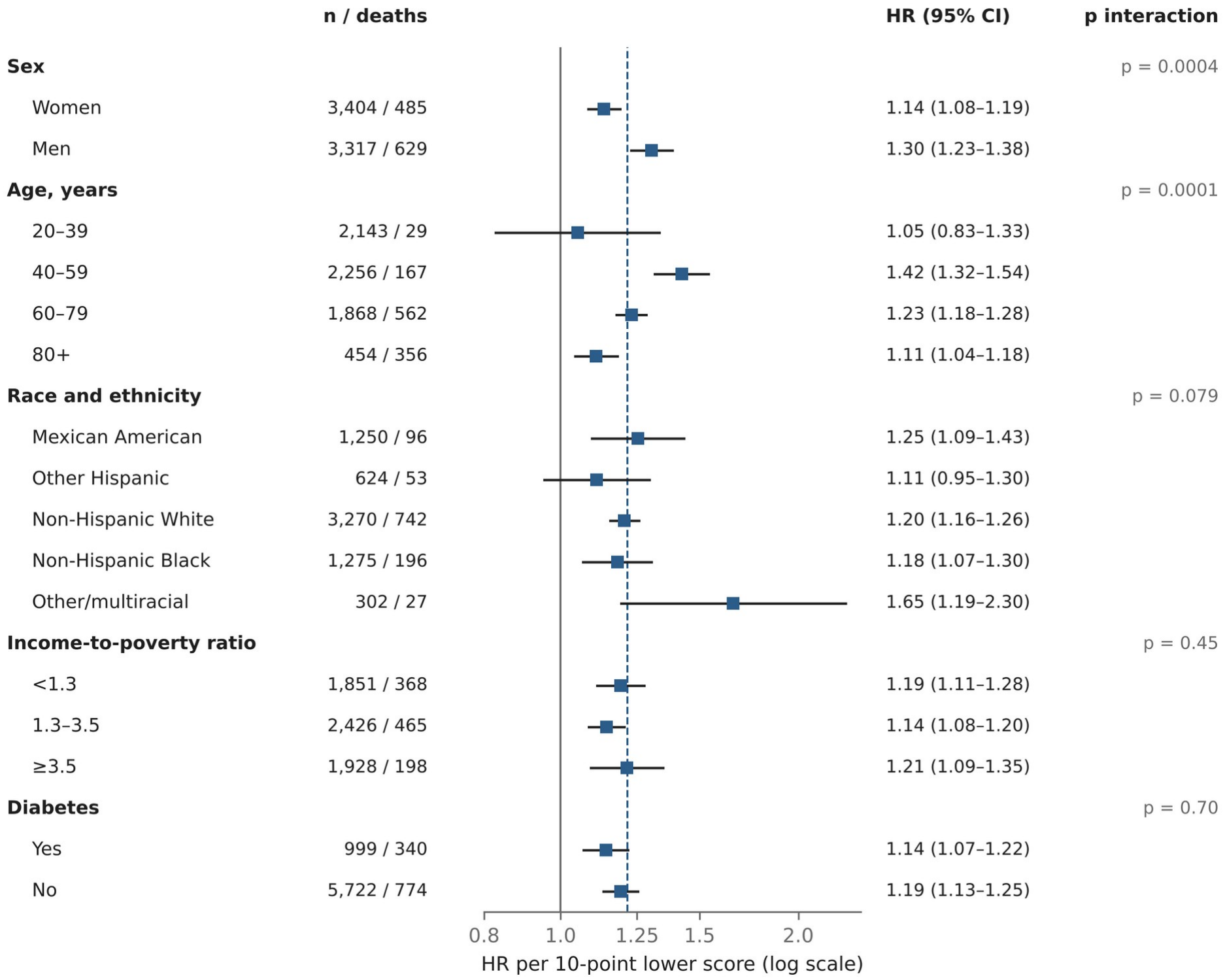
Hazard ratio per 10-point lower Ayora Score by subgroup, adjusted for age and sex where they vary within the subgroup (log scale). Squares are point estimates and lines 95% confidence intervals; the solid line marks no association (HR 1) and the dashed line the overall HR (1.21). p values are for the score-by-subgroup interaction.

**Table 3.** Hazard ratio per 10-point lower score by subgroup.

| **Subgroup** | **n** | **Deaths** | **HR (95% CI)** | **C** | **10-y mortality, %, Q1/Q2/Q3/Q4** | **p interaction** |
|---|---|---|---|---|---|---|
| Women | 3,404 | 485 | 1.14 (1.08–1.19) | 0.866 | 13.4 / 10.7 / 7.9 / 4.9 | 0.0004 |
| Men | 3,317 | 629 | 1.30 (1.23–1.38) | 0.859 | 15.6 / 11.9 / 8.7 / 4.7 |  |
| Age 20–39 y | 2,143 | 29 | 1.05 (0.83–1.33) | 0.678 | 1.4 / 1.1 / 1.1 / 0.7 | 0.0001 |
| Age 40–59 y | 2,256 | 167 | 1.42 (1.32–1.54) | 0.704 | 8.3 / 5.1 / 2.5 / 1.9 |  |
| Age 60–79 y | 1,868 | 562 | 1.23 (1.18–1.28) | 0.687 | 33.0 / 20.7 / 18.9 / 19.4 |  |
| Age 80+ y | 454 | 356 | 1.11 (1.04–1.18) | 0.589 | 73.3 / 73.6 / 58.5 / 67.9 |  |
| Mexican American | 1,250 | 96 | 1.25 (1.09–1.43) | 0.846 | 7.6 / 6.1 / 1.2 / 1.6 | 0.079 |
| Other Hispanic | 624 | 53 | 1.11 (0.95–1.30) | 0.897 | 4.7 / 4.1 / 8.7 / 0.8 |  |
| Non-Hispanic White | 3,270 | 742 | 1.20 (1.16–1.26) | 0.860 | 16.7 / 13.6 / 9.8 / 5.6 |  |
| Non-Hispanic Black | 1,275 | 196 | 1.18 (1.07–1.30) | 0.836 | 12.8 / 9.3 / 6.4 / 3.8 |  |
| Other/multiracial | 302 | 27 | 1.65 (1.19–2.30) | 0.862 | 11.0 / 1.2 / 4.1 / 3.3 |  |
| Income-to-poverty <1.3 | 1,851 | 368 | 1.19 (1.11–1.28) | 0.865 | 18.5 / 18.1 / 10.9 / 7.7 | 0.45 |
| Income-to-poverty 1.3–3.5 | 2,426 | 465 | 1.14 (1.08–1.20) | 0.859 | 17.0 / 14.5 / 11.0 / 6.1 |  |
| Income-to-poverty ≥3.5 | 1,928 | 198 | 1.21 (1.09–1.35) | 0.849 | 7.5 / 5.2 / 5.0 / 3.1 |  |
| Diabetes | 999 | 340 | 1.14 (1.07–1.22) | 0.748 | 25.6 / 28.8 / 25.4 / 11.2 | 0.70 |
| No diabetes | 5,722 | 774 | 1.19 (1.13–1.25) | 0.865 | 11.2 / 9.2 / 7.2 / 4.8 |  |

Adjusted for age and sex where they vary within the subgroup. C-statistics within age groups are lower because age varies little inside each group. Quartiles use the overall cut-points; Q1 = lowest score. Income-to-poverty ratio was missing for 516 participants.

### Sensitivity analyses

Hazard ratios were similar after excluding deaths in the first two years (1.19, 1.14–1.23), excluding baseline cardiovascular disease or cancer (1.19, 1.12–1.26), and adding smoking, body mass index and systolic blood pressure (1.21, 1.16–1.27), and were slightly higher with the all-available-marker score (1.26, 1.21–1.32; Supplementary Table S3). The 43 participants with suppressed scores were of similar age (weighted mean 48.4 vs 47.0 years), more often women (76% vs 51%) and had higher weighted mortality (20.2%, standard error 7.7 percentage points, vs 12.2%).

### Post hoc analysis (not registered)

In the post hoc crossover analysis, 673 of the 1,824 participants from 2005–2006 (36.9%) had a different score (changes from −3 to +4 points; 626 changed by +1 point), and 40 (2.2%) changed quartile, 38 of them to a higher quartile; no score changed in other cycles. The HR per 10-point lower score was 1.22 (1.17–1.26), against 1.21 in the primary analysis; quartile HRs against the highest quartile were 1.95 (1.60–2.36), 1.38 (1.12–1.72) and 1.00 (0.79–1.26), and ΔC was 0.009 (0.007–0.012) (Supplementary Table S4).

## Discussion

### Principal findings

In this pre-registered evaluation, a lower laboratory-core Ayora Score was associated with higher all-cause and cardiovascular mortality over 11 years after adjustment for age and sex, in all sensitivity analyses. The gradient lay in the lower half of scores: participants scoring 62 or below had about 1.9 times the hazard of those scoring 91 or above, whereas scores from 78 to 99 carried similar risk. The score added little discrimination beyond age and sex, less than phenotypic age, and there was no clear evidence that it adds to PREVENT.

### Interpretation and comparison with other studies

In NHANES 1999–2010, phenotypic age, whose weights were fitted to mortality in NHANES III, raised the 10-year AUC from 0.855 with age alone to 0.879,[2] similar to the 0.025 gain in C we observed, although the comparisons are not identical. In the Health and Retirement Study, chronological age explained mortality better than several summary biological-age measures.[18] The gain of 0.009, for an index not fitted to outcomes, is about one-third of that for phenotypic age.

The association was stronger in men than in women and, among older participants, weaker at ages 80 and over. Weaker associations at older ages may reflect selective survival, competing causes of death and top-coding of age at 80. The sex difference was not anticipated and needs confirmation in other cohorts.

As decision support, the score therefore seems more useful for flagging adverse profiles than for ranking favorable ones.

### Strengths and limitations

The study was registered in advance, and the scores and analysis script were locked and hashed before outcome data were linked. The full analysis was run once, unchanged. Estimates were survey-weighted in a national sample with long follow-up, and all registered primary and secondary results are reported, including those unfavourable to the score.

The study has limitations. It is observational and evaluates the laboratory core only (at most four of nine domains), so results do not apply to the full index. CRP was measured with a standard rather than a high-sensitivity assay, markers were measured once, and baseline disease was self-reported. Medication use was not analyzed; because lipid- and glucose-lowering drugs change several inputs, a treated participant may score better than their underlying risk.

Markers were analyzed as released. Several were measured in different laboratories or on different instruments across cycles (Supplementary Table S2). NCHS crossover equations for ApoB and glucose were not applied in the primary analysis; applying them post hoc changed the results little. Cycle-specific heterogeneity was not examined.

The proportional hazards assumption was not met for the score. The public-use mortality files perturb cause of death for a small share of records, follow-up ends in 2019, and the 43 participants with suppressed scores had higher, though imprecisely estimated, mortality. Per-domain abstention rates, named in the registration, are not reported. As observed mortality was not ordered in several subgroups, the score should not be presented as equally informative in all groups. The classification relied on a reading chosen after the results were known. Departures from the registration, including the on-hold 2015–2018 consistency cohort, are listed in Supplementary Table S6. Because the scoring rules are proprietary, others cannot recompute the scores; the published hashes allow verification, not reproduction. Finally, the study was funded and led by the score’s owner; independent replication is needed.

### Implications and future research

Under the principal investigator’s reading of the gradient criterion, the results support the registered statement that, in a US national cohort, a lower Ayora Score was associated with higher all-cause mortality independent of age and sex. They do not support claims that the score predicts longevity, measures biological age or adds to standard cardiovascular risk scores, or that changing a score changes risk. Next steps include the 2015–2018 cohort, the phase-2 analyses, other cohorts, the full-coverage score and prospective study of whether score changes track outcomes.

## Conclusions

A lower laboratory-core Ayora Score was associated with higher all-cause mortality in US adults after adjustment for age and sex. The association was concentrated in the lower half of scores and the added discrimination was small.

## Declarations

### Data availability

NHANES and the Linked Mortality Files are publicly available from NCHS. Score files and scoring inputs are not shared because Sarasa LLC treats them as proprietary; their SHA-256 hashes are recorded in the registration.

### Code availability

The analysis code is not shared at this time; the frozen analysis script is identified by its SHA-256 hash in the registration. The registration stated that code would be shared with the report, so this is a departure from the registration (Supplementary Table S6). The scoring engine and score files are proprietary and are not shared.

### Use of AI tools

A.T. used an AI system (Claude, Anthropic) to help draft and edit this manuscript and its supplement, to help write and review analysis and figure code, and to check reported numbers against the analysis output. A.T. ran all analyses and fitted all models, reviewed all of the AI output and is responsible for it. R.K. used an AI system (Claude, Anthropic) to assist in drafting the registration text, the TRIPOD+AI reporting supplement and a working draft of this manuscript, to check delivered files against the registered hashes, and to run the frozen scoring program for the post hoc analysis. The AI system did not fit any outcome model or run the statistical analysis. R.K. reviewed all of its output and is responsible for it.

### Author contributions

A.T.: methodology, software, formal analysis, data curation, visualization, writing – original draft. R.K.: conceptualization, funding acquisition, resources (the Ayora Score and its scoring engine), supervision, writing – review and editing. Both authors approved the final manuscript.

### Ethics approval

The study used only public, de-identified data from the National Center for Health Statistics. The principal investigator determined that it does not involve human subjects as defined in 45 CFR 46.102(e). It was not reviewed by an institutional review board. This statement replaces the statement in the registration that a written institutional review board determination would be obtained; none was obtained, and this is listed as a departure from the registration.

### Disclaimer

This is an analysis of public-use data from the National Center for Health Statistics. The analysis and conclusions are those of the authors and do not represent the views of, or an endorsement by, NCHS or the Centers for Disease Control and Prevention.

