## Supplementary Tables S1-S6 for "Evaluation of the Ayora Score against all-cause and cardiovascular mortality in US adults: a pre-registered cohort study in NHANES 2005–2010"


##### Contents


Table S1. Participant flow by NHANES cycle

Table S2. Measurement of the 10 primary markers by NHANES cycle (TRIPOD+AI item 9b)

Table S3. Registered sensitivity analyses

Table S4. Post hoc analysis applying NCHS crossover equations to 2005–2006 ApoB and glucose (S4a–S4d)

Table S5. TRIPOD+AI checklist (evaluation study)

Table S6. Departures from the registration


Counts are unweighted; hazard ratios are survey-weighted and adjusted for age and sex unless stated otherwise. All numbers are taken from the output of the frozen analysis script (run of 27 November 2026) and of the post hoc crossover analysis (December 2026).

#### Table S1. Participant flow by NHANES cycle

| Step | 2005–2006 | 2007–2008 | 2009–2010 | Total |
| --- | --- | --- | --- | --- |
| All NHANES participants | 10,348 | 10,149 | 10,537 | 31,034 |
| Aged 20 years or older | 4,979 | 5,935 | 6,218 | 17,132 |
| Examined at the mobile examination center | 4,773 | 5,707 | 6,059 | 16,539 |
| In the morning fasting subsample (fasting weight > 0) | 1,982 | 2,359 | 2,623 | 6,964 |
| Not pregnant | 1,836 | 2,337 | 2,595 | 6,768 |
| Eligible for mortality linkage (final pre-lock cohort) | 1,835 | 2,337 | 2,592 | 6,764 |
| Score suppressed by the engine as insufficient | 11 | 7 | 25 | 43 |
| Missing follow-up time | 0 | 0 | 0 | 0 |
| **Primary analysis set** | **1,824** | **2,330** | **2,567** | **6,721** |

Each row gives the number remaining after that criterion (rows 1–6 and 9) or the number excluded at that step (rows 7–8). The 2005–2006 analysis set (1,824; 27.1% of 6,721) is the group to which the post hoc crossover equations were applied (Table S4). Participants with suppressed scores are compared with scored participants in the Results.

##### Table S1 (continued). Participants in the PREVENT comparison (H3)

| Step | n |
| --- | --- |
| Primary analysis set | 6,721 |
| Excluded: age outside 30–79 years | 1,513 |
| Excluded: self-reported cardiovascular disease | 592 |
| Excluded: cardiovascular disease status unknown | 29 |
| Excluded: PREVENT could not be computed (inputs outside the valid ranges or missing) | 738 |
| **PREVENT comparison set (99 cardiovascular deaths)** | **3,849** |

PREVENT was computed with the preventr package (version 0.11.0), supplemented by the authors’ implementation of the published equations for 31 participants outside the package’s limits but within the published range.

### Table S2. Measurement of the 10 primary markers by NHANES cycle (TRIPOD+AI item 9b)

Source: NCHS data-file documentation and laboratory procedure manuals for each cycle (files TRIGLY, APOB, HDL, CRP, GLU, GHB and BIOPRO; suffixes D, E and F). All markers were measured centrally on specimens collected at the mobile examination centers. Units are those released by NCHS, except CRP, which was converted from mg/dL to mg/L.

| Marker (variable, unit) | 2005–2006 | 2007–2008 | 2009–2010 | Change between cycles and NCHS guidance | Handling in this study |
| --- | --- | --- | --- | --- | --- |
| Apolipoprotein B (LBXAPB, mg/dL) | Johns Hopkins Lipid Laboratory; Dade Behring BN100 nephelometric immunoassay | University of Minnesota; Dade Behring (Siemens) BN ProSpec nephelometric immunoassay | University of Minnesota; Siemens BN ProSpec (unchanged) | Laboratory and instrument changed in 2007. NCHS crossover (Deming regression, $n = 168$, $r = 0.984$): 2005–06 value = 1.084 × 2007–08 value; NCHS states the equations should be used to trend the data. | Released values in the primary analysis. Crossover applied (2007–08 scale = 0.923 × 2005–06 value) in the post hoc analysis (Table S4). |
| HDL cholesterol (LBDHDD, mg/dL) | Johns Hopkins; direct HDL (dextran sulfate/Mg2+ with PEG-modified enzymes), Roche reagents on Hitachi 717 and 912 | University of Minnesota; direct HDL, same principle, Roche Modular P | University of Minnesota; Roche Modular P (no change) | Laboratory and instrument changed in 2007. NCHS corrected 2005–06 values for calibration bias and cautions that method effects may affect trends; no further adjustment is given. | Released values. |
| LDL cholesterol (LBDLDL, mg/dL) | Calculated (Friedewald); blank when triglycerides > 400 mg/dL | Calculated, same formula | Calculated, same formula | Calculation unchanged; inherits the HDL and triglyceride laboratory changes. | Released values; left blank when triglycerides > 400 mg/dL; fasting window applied. |
| Triglycerides (LBXTR, mg/dL) | Johns Hopkins; enzymatic, Roche Hitachi 717 (2005) and 717/912 (2006) | University of Minnesota; enzymatic (glycerol-blanked), Roche Modular P | University of Minnesota; Roche Modular P (no change) | Laboratory and instrument changed in 2007. NCHS: no adjustment of values was necessary. | Released values; fasting window applied. |
| C-reactive protein (LBXCRP, mg/dL; entered as mg/L) | University of Washington; latex-enhanced nephelometry (standard assay, not high-sensitivity) | Same laboratory and method | Same laboratory and method | No change across the three cycles. | Converted × 10 to mg/L; values below the detection limit entered as < 0.2 mg/L; standard assay stated as a limitation. |
| Insulin, fasting (LBXIN, µU/mL) | University of Minnesota; Mercodia sandwich ELISA | University of Minnesota; Mercodia ELISA | Mercodia ELISA, switched in late 2009 to Roche Elecsys 2010 chemiluminescent immunoassay | Method changed within 2009–10; Mercodia values about 7% higher (crossover, $n = 346$). NCHS adjusted the 2010 results to match the earlier method. | Released (NCHS-harmonized) values; fasting window applied. |
| HbA1c (LBXGH, %) | University of Minnesota; HPLC, Tosoh A1c 2.2 Plus | University of Minnesota; HPLC, Tosoh A1c G7 | University of Minnesota; Tosoh A1c G7 (no change) | Instrument changed in 2007. Both NGSP-standardized and within NGSP bias criteria; NCHS withdrew an earlier crossover equation and re-released 2007–10 data unchanged. | Released values. |
| Glucose, fasting plasma (LBXGLU, mg/dL) | University of Minnesota; hexokinase, Roche/Hitachi 911 | University of Minnesota; hexokinase, Roche Modular P | University of Minnesota; hexokinase (no change) | Instrument changed in 2007. NCHS crossover (Deming regression, $n = 143$): 2007–08 value = 2005–06 value + 1.148 mg/dL; NCHS states the equations should be used to trend the data. | Released values in the primary analysis. Offset applied in the post hoc analysis (Table S4). |
| Uric acid (LBXSUA, mg/dL) | Collaborative Laboratory Services; uricase timed-endpoint, Beckman Synchron LX20 | Same laboratory; LX20 in 2007, Beckman UniCel DxC800 from 2008 | Same laboratory; DxC800 (same method) | Instrument changed in 2008; same reaction principle. No NCHS adjustment. | Released values. |
| Gamma-glutamyl transferase (LBXSGTSI, U/L) | Collaborative Laboratory Services; enzymatic rate, Beckman Synchron LX20 | Same laboratory; LX20 in 2007, DxC800 from 2008 | Same laboratory; DxC800 (same method) | Instrument changed in 2008; same reaction principle. No NCHS adjustment. | Released values. |

Fasting window: triglycerides, LDL cholesterol, glucose and insulin set to missing outside 8.5 to under 24 hours of fasting. Cycle-specific heterogeneity in the score–mortality association was not examined.

### Table S3. Registered sensitivity analyses

| Analysis | n | Deaths | HR per 10-point lower score (95% CI) |
| --- | --- | --- | --- |
| Primary analysis (reference) | 6,721 | 1,114 | 1.21 (1.17–1.26) |
| S1: deaths in the first 2 years excluded | 6,583 | 976 | 1.19 (1.14–1.23) |
| S2: self-reported cardiovascular disease or cancer at baseline excluded | 5,471 | 564 | 1.19 (1.12–1.26) |
| S3: further adjusted for smoking, body mass index and systolic blood pressure (complete cases) | 6,393 | 1,023 | 1.21 (1.16–1.27) |
| S7: score computed from every marker available in each cycle | 6,721 | 1,114 | 1.26 (1.21–1.32) |

All-cause mortality; survey-weighted Cox models adjusted for age and sex (S3 additionally for the listed covariates). Sensitivity analyses S4–S6 were registered for a second phase and are not reported here.

### Table S4. Post hoc analysis applying NCHS crossover equations to 2005–2006 ApoB and glucose

After the primary results were known, the NCHS crossover equations were applied to the 1,824 participants from 2005–2006 in the analysis set (ApoB × 0.923; glucose + 1.148 mg/dL), the scores were recomputed by the same frozen engine, and the primary models were repeated with the primary quartile cut-points (62, 77 and 90). The adjusted input file and scores were hashed and recorded in a dated registration update (13 December 2026) before any model was fitted. This analysis is exploratory.

#### S4a. Change in score among 2005–2006 participants (n = 1,824)

| Change in score (points) | −3 | −2 | −1 | 0 | +1 | +2 | +3 | +4 |
| --- | --- | --- | --- | --- | --- | --- | --- | --- |
| Participants | 1 | 2 | 23 | 1,151 | 626 | 15 | 5 | 1 |

673 participants (36.9%) had a different score; mean change +0.35 points, median 0. No score changed in the 2007–2008 or 2009–2010 cycles.

#### S4b. Quartile before and after adjustment (2005–2006 participants)

| Primary quartile | Adjusted Q1 | Adjusted Q2 | Adjusted Q3 | Adjusted Q4 | Total |
| --- | --- | --- | --- | --- | --- |
| Q1 (9–62) | 508 | 9 | 0 | 0 | 517 |
| Q2 (63–77) | 1 | 486 | 12 | 0 | 499 |
| Q3 (78–90) | 0 | 0 | 426 | 17 | 443 |
| Q4 (91–99) | 0 | 0 | 1 | 364 | 365 |

40 participants (2.2%) changed quartile: 38 to a higher quartile and 2 to a lower quartile.

#### S4c. Hazard ratios, all participants (n = 6,721; 1,114 deaths)

| Estimate | Primary (locked scores) | Crossover-adjusted scores (post hoc) |
| --- | --- | --- |
| HR per 10-point lower score | 1.21 (1.17–1.26) | 1.22 (1.17–1.26) |
| Quartile 1 vs quartile 4 | 1.89 (1.55–2.29) | 1.95 (1.60–2.36) |
| Quartile 2 vs quartile 4 | 1.35 (1.09–1.69) | 1.38 (1.12–1.72) |
| Quartile 3 vs quartile 4 | 0.95 (0.75–1.21) | 1.00 (0.79–1.26) |

#### S4d. Discrimination, all participants

| Estimate | Primary (locked scores) | Crossover-adjusted scores (post hoc) |
| --- | --- | --- |
| Harrell's C, age + sex | 0.853 | 0.853 |
| Harrell's C, age + sex + score (95% CI) | 0.862 (0.850–0.874) | 0.862 (0.850–0.874) |
| $\Delta C$ (95% CI) | 0.009 (0.007–0.012) | 0.009 (0.007–0.012) |

Confidence intervals for C and $\Delta C$ from 500 survey-bootstrap replicates. The primary columns reproduce the locked primary analysis exactly. The post hoc run used the registered baseline data file (SHA-256 beginning ba34f4c8), the same file as the frozen primary run.

### Table S5. TRIPOD+AI checklist (evaluation study)

Checklist: Collins GS et al. BMJ 2024;385:e078378. Item wording is shortened. Locations refer to manuscript sections; page numbers will be added when the manuscript is formatted for the target journal. The study evaluates an existing physician-authored score; no model was developed or updated, so development-only items are N/A.

| Item | TRIPOD+AI item (shortened) | Where reported | Status |
| --- | --- | --- | --- |
| **Title and abstract** | | | |
| 1 | Title: evaluation of a prediction model, population and outcome | Title | Yes |
| 2 | Abstract per TRIPOD+AI for Abstracts | Abstract (structured) | Yes |
| **Introduction** | | | |
| 3a | Healthcare context, rationale, existing models | Introduction, paragraphs 1–3 | Yes |
| 3b | Target population, intended purpose, intended users | Introduction, paragraph 3 | Yes |
| 3c | Known health inequalities between sociodemographic groups | Subgroup hypothesis (H4) stated in the Introduction; known inequalities not discussed | Partly |
| 4 | Objectives, including evaluation or development | Introduction, final paragraph (H1–H4; evaluation only) | Yes |
| **Methods** | | | |
| 5a | Data sources and representativeness | Methods: Data source and participants | Yes |
| 5b | Dates of data collection and end of follow-up | Methods: Data source and participants; Outcomes | Yes |
| 6a | Setting and centers | Methods: Data source and participants (mobile examination centers) | Yes |
| 6b | Eligibility criteria | Methods: Data source and participants; Figure 1; Table S1 | Yes |
| 6c | Treatments received and how handled | Medication use not analyzed; stated in Strengths and limitations | Partly |
| 7 | Data preparation and quality checking | Methods: Index (registered data-handling decisions); not checked separately by subgroup | Partly |
| 8a | Outcome definition, time horizon, assessment | Methods: Outcomes | Yes |
| 8b | Qualifications of outcome assessors | National Death Index linkage; no subjective assessment | N/A |
| 8c | Blinding of outcome assessment | Methods: Index and Outcomes (scores locked before outcome data were read) | Yes |
| 9a | Choice of predictors | Development-only item | N/A |
| 9b | Predictor definitions, how and when measured | Methods: Index; Table S2 | Yes |
| 9c | Assessors of subjective predictors | All inputs are laboratory measurements | N/A |
| 10 | Sample size | Methods: Sample size (all eligible participants; no formal calculation) | Partly |
| 11 | Handling of missing data | Methods: Statistical analysis (Missing data) | Yes |
| 12a | How data were used (development, evaluation) | Development-only item; all data used for evaluation | N/A |
| 12b | Handling of predictors | Development-only item | N/A |
| 12c | Model type, building, tuning | Development-only item; score pre-specified and frozen | N/A |
| 12d | Heterogeneity across clusters | Survey design accounted for (Statistical analysis); cycle heterogeneity not examined (Limitations) | Partly |
| 12e | Performance measures and rationale | Methods: Statistical analysis (H1–H4, Calibration) | Yes |
| 12f | Model updating | No updating; no score-to-risk mapping fitted | N/A |
| 12g | How predictions were calculated for evaluation | Methods: Index (frozen engine, scoring runner) | Yes |
| 13 | Class imbalance methods | None used | N/A |
| 14 | Approaches to model fairness | Subgroups by sex, age, race and ethnicity, income and diabetes (Methods: Subgroups; Results; Table 3; Figure 4); not framed as fairness | Partly |
| 15 | Model output and thresholds | Development-only item; no clinical threshold defined | N/A |
| 16 | Differences between development and evaluation data | No development dataset; laboratory core differs from the full index (Methods: Index; Limitations) | Partly |
| 17 | Ethics approval and consent | Methods: Ethics; Declarations: Ethics approval (no institutional review board review; departure in Table S6) | Yes |
| **Open science** | | | |
| 18a | Funding and role of funders | Declarations: Funding | Yes |
| 18b | Conflicts of interest | Declarations: Competing interests | Yes |
| 18c | Protocol availability | Methods: Study design and registration (protocol of 15 | Partly |

| | | | |
|---|---|---|---|
| | | November 2026, referenced in the registration) | |
| 18d | Registration | Title page; Abstract; Methods: Study design and registration | Yes |
| 18e | Data sharing | Declarations: Data availability | Yes |
| 18f | Code sharing | Declarations: Code availability (not shared; departure from registration stated) | Yes |
| 19 | Patient and public involvement | Methods: Patient and public involvement | Yes |
| **Results** | | | |
| 20a | Participant flow, outcomes, follow-up | Results: Participants; Figure 1; Table S1 | Yes |
| 20b | Participant characteristics and missing data | Table 1 | Yes |
| 20c | Comparison with development data | No development dataset | N/A |
| 21 | Participants and events in each analysis | Tables 2–3; Tables S3–S4 | Yes |
| 22 | Full model specification or access | Development-only item; proprietary engine identified by hash (Methods: Index; Data availability) | N/A |
| 23a | Performance with CIs, including subgroups | Results; Tables 2–3; Figures 2–4 | Yes |
| 23b | Heterogeneity across clusters | Not examined (stated in Limitations) | No |
| 24 | Results of model updating | No updating | N/A |
| **Discussion** | | | |
| 25 | Overall interpretation, including fairness | Discussion: Principal findings; Interpretation (sex and age differences discussed) | Yes |
| 26 | Limitations | Discussion: Strengths and limitations | Yes |
| 27a | Handling of poor-quality or unavailable inputs in practice | Development-only item | N/A |
| 27b | User interaction and expertise required | Development-only item | N/A |
| 27c | Next steps for future research | Discussion: Implications and future research | Yes |

Of 52 items: 29 reported, 8 partly reported, 1 not reported and 14 not applicable.

#### Table S6. Departures from the registration

Registration: OSF, https://osf.io/ukj7p (21 November 2026), with dated updates of 25 and 29 November and 13 and 16 December 2026.

| Item | As registered | As done | Where reported |
|---|---|---|---|
| Ethics review | A written institutional review board determination would be obtained | None obtained; the principal investigator determined that the study does not involve human subjects (45 CFR 46.102(e)) | Methods: Ethics; Declarations |
| NHANES 2015–2018 consistency cohort | Secondary cohort of this study | Put on hold by the principal investigator; not reported | Discussion: limitations |
| Code sharing | Analysis code shared with the report | Not shared at this time; the frozen script is identified by its SHA-256 hash | Declarations: Code availability |
| Per-domain abstention rates; exploratory hazard ratio per domain | To be reported | Not possible: domain scores were not released to the analyst (recorded in the updates of 25 and 29 November 2026) | Discussion: limitations |
| Sensitivity analysis 7 (all-available-marker score) | Primary model repeated on the all-available-marker score | Fitted in the 6,721 participants with both scores; the 4 participants with only an all-available score (1 death) are not in the model (update of 29 November 2026) | Table S3 |
| Sensitivity analyses 4, 5 and 6 | Multiple imputation; restricted-use follow-up through 2022; VO2max sub-cohort (phase 2) | Not run; phase 2 is on hold | Table S3 note |
| Quartile cut-points and descriptive counts | Script run once in full | Quartile cut-points and the descriptive counts for the all-available and PREVENT sets were read after the run from the same code or data, without fitting any model (update of 29 November 2026) | Methods: Locking and software; Table S1 |
| Post hoc crossover analysis | Not registered | Added after the primary results were known; files hashed and recorded on 13 | Methods; Results; Table S4 |

| | | | |
| --- | --- | --- | --- |
| | | December 2026 before any model was fitted; result recorded on 16 December 2026 | |
| Classification against the registered criteria | Criterion for Strong: “Monotonic quartile gradient (trend $p < 0.05$)” | Classified as Strong on 27 November 2026, after the results were known, by reading the criterion as the trend test (quartile point estimates were not strictly ordered); both readings recorded on 29 November 2026 | Results; Discussion |
